# Outformer: inferring outdoor time from wearables at scale

**DOI:** 10.64898/2026.12.07.26369843

**Authors:** Abram Schönfeldt, Eleanor Wiesler, Shing Chan Chang, Laura Brocklebank, Ben Maylor, Ronald Clark, Aiden Doherty

## Abstract

**Introduction:** Spending time outdoors has important health implications but has not been accurately measured at scale. Therefore, the aim of this study was to develop a method for detecting outdoor time using wrist-worn devices measuring light, temperature and acceleration.

**Method:** The model was developed using data from 184 participants (135 in the training dataset, 19 in the internal test dataset and 30 in the external test dataset) who wore an Axivity AX3 wrist-worn device under free-living conditions, together with a body-worn camera for one waking day. The camera images were used to obtain reference labels of indoor and outdoor time, and the use of a vision-language model was explored to speed up the annotation process. The best performing model, which used a multi-modal (light, temperature, and acceleration), transformer-based approach, was then used to infer outdoor time in over 100,000 participants who wore an Axivity AX3 in the UK Biobank in order to assess the face validity of the measurement.

**Results:** The multi-modal, transformer-based model achieved a median Cohen’s *κ*-score of 0.75 (Q1-Q3: 0.58-0.87) on the internal test dataset (adults aged 18-91 years) and 0.59 (Q1-Q3: 0.44-0.69) on the external test dataset (adults aged ≥ 50 years). This surpasses the performance of a model using the light readings alone by a wide margin (median Cohen’s *κ* of 0.33 (Q1-Q3: 0.12-0.44) and 0.16 (Q1-Q3: 0.00-0.44) on the internal and external test datasets, respectively). Model-inferred outdoor time in the UK Biobank exhibited expected seasonal and diurnal trends and was positively associated with self-reported health. It was substantially higher than self-reported outdoor time, particularly during the summer, with mean differences of nearly 1 hour in winter and nearly 3 hours in summer.

**Conclusions:** Wearable-derived outdoor time opens a new avenue for exploring environmental factors impacting health in large-scale population health studies.

## 1 INTRODUCTION

Exposure to outdoor environments is widely accepted as a determinant of physical and mental health [25]. Spending more time outdoors can provide an individual with greater exposure to nature and green or blue spaces, sunlight, space for physical activity, exposure to immunity-boosting allergens, and opportunities for social contact, all of which are associated with better health outcomes [20, 23, 26, 29]. For example, sunlight exposure is associated with lower risk of depressive symptoms, seasonal affective disorder, and insomnia. On the other hand, extreme exposure to ultraviolet (UV) radiation is associated with a higher risk of skin cancer [21].

Despite the impact that outdoor time can have on health outcomes, means of quantifying outdoor time in large-scale population health studies are underdeveloped. Population health studies have historically relied upon global positioning system (GPS) monitoring, behavioural surveys, or cameras to detect outdoor time in research subjects [9, 17, 32]. GPS and camera-based studies are intrusive, and behavioural surveys can be inaccurate due to recall and social desirability bias. In contrast, simple wrist-worn devices with integrated light sensors provide a more scalable solution to quantifying outdoor time in population health studies. For example, the Axivity AX3 wrist-worn triaxial accelerometer, worn for seven days by over 100,000 participants in the UK Biobank and over 20,000 participants in the China Kadoorie Biobank [10], [7] has inbuilt light and temperature sensors that have been largely underutilised by the population health community [8]. The Axivity light sensor has been used to study how daytime and nighttime light exposure relates to outcomes such as psychiatric disorders [5], incidence of type 2 diabetes [31], and mortality [30].

However, light exposure and being in outdoor environments are two distinct exposures. For example, some light readings in outdoor environments are indistinguishable from indoor environments when examining the lux values alone. As a consequence, it is difficult to accurately infer outdoor environments from wearable light sensors using simple threshold-based approaches [13, 24]. Although several methods have been proposed to detect outdoor periods of time from wearable sensors, these methods were developed for different sensors [33], such as GPS [19, 24], with different placements [2, 13, 15, 19, 24], and often with limited or no free-living evaluation. Free-living evaluation tests measurement approaches against a criterion measurement in naturalistic conditions, ideally capturing a representative set of behaviours from a representative set of participants [16]. This matters because performance estimated in laboratory settings often overestimates performance in free-living conditions [12].

We therefore set out to develop and externally validate approaches using a wrist-worn device measuring light, temperature, and acceleration to estimate outdoor time. We first aimed to evaluate the performance of this model in free-living conditions against observed wearable camera images. Following this, we aimed to assess the face validity of the model to identify expected variations across temporal and participant characteristics in 100,000 UK Biobank participants.

## 2. METHODS

### 2.1 Study participants

We created a dataset of free-living behaviour in indoor and outdoor environments captured by wrist-worn Axivity AX3 devices, which we call Outdoor24. Data was originally collected in two different studies, CAPTURE24 [6, 14], and a validation study in British older adults [4]. This latter study was conducted to inform the classification of device-based movement behaviours in the English Longitudinal Study of Ageing (ELSA). For brevity, we will refer to it as the ELSA validation study, though it is important to note that the study does not actually comprise ELSA participants. CAPTURE24 recruited ambulant adult participants within Oxfordshire and collected data from 157 participants over 2014-2015. The ELSA validation study recruited older ambulant adults (50+) from across the UK and collected data from 84 participants over October 2021 to November 2022.

Eligible participants for the CAPTURE24 and ELSA validation studies provided written, informed consent prior to any study procedures taking place. Ethical approval of all experimental protocols in the CAPTURE24 study was granted by the University of Oxford Inter-Divisional Research Ethics Committee (Ref SSD/CUREC1A/13–262), and the ELSA validation study was approved by the University College London (UCL) Research Ethics Committee. The egocentric images from these studies are not publicly available due to the sensitive nature of the images, but the labelled accelerometer data from the Oxfordshire study is publicly available at https://ora.ox.ac.uk/objects/uuid:99d7c092-d865-4a19-b096-cc16440cd001. Wearable data from the ELSA validation study will be made publicly available in 2027.

### 2.2 Wearable devices and reference measurements

An Axivity AX3, which captures light (1Hz), temperature (1Hz), and triaxial acceleration (100Hz), was worn on the wrist, and a wearable camera, the OMG Life Autographer (defunct), was worn on the chest for a full day. The wearable camera captured images at a variable frame-rate, with a median time between images of 24s in CAPTURE24 and 1m 20s in the ELSA validation study. The sequences of images captured by the cameras allowed annotators to determine when participants were indoors and outdoors. The datasets were labelled as follows: (1) Dark, blurred, or obscured images were labelled as ‘uncodeable’. (2) Images of a participant within a vehicle were labelled as ‘indoor’. (3) Images with a participant entering or exiting an indoor space were labelled according to the direction of travel (i.e., entering an indoor space was labelled as ‘indoor’ and exiting an indoor space was labelled as ‘outdoor’). (4) Fully enclosed spaces such as a shed or house were labelled ‘indoor’. (5) Partially enclosed outdoor spaces underneath a cover or roof were labelled ‘outdoor’. Otherwise, data were labelled as outdoors. Manual annotation is laborious, so we investigated using generative vision-language models (VLMs), which can be prompted to answer questions about images, such as “Was this image taken indoors or outdoor?” and we studied whether the VLMs could produce sufficient quality annotations for the purpose of model training. We made use of the BLIP2 model by Li et al [18]. The model was prompted, “Question: Was this image taken indoors or outdoors? Options: indoors, outdoors, Answer:” Text was generated using beam search with four beams. To test the quality of VLM labels, we manually annotated 20 participants in CAPTURE24 and 30 participants in ELSA and compared the manual annotation given to each frame to its VLM-given label. We report detailed performance measures in the results. The high-quality of the VLM-derived labels (CAPTURE24 median *κ* = 0.89, Q1-Q3: 0.82-0.98; ELSA median *κ* = 0.82, Q1-Q3: 0.76-0.86), motivated our decision to use VLM-derived labels for model training. The manually labelled participants were reserved for testing the best-found model, so that the reported performance is relative to a human-derived reference.

### 2.3 Outformer: developing a wearable outdoor classifier

The newly created Outdoor24 dataset allowed us to train and test machine learning approaches for recognising periods of outdoor time from wrist-worn Axivity AX3 devices. This involved 2 tasks: *model selection* - out of a proposed set of models, select the best one, and *performance estimation* - using the best-found model, get a good estimate of how well the model will perform on unseen participants.

Our initial hypothesis was that outdoor periods would be possible to identify from the light readings alone. To test this, we fitted logistic regression models on the average light reading over 30 second windows, with the binary outcome indoors or outdoors. Choosing 30 second windows was motivated by the sampling frequency of the indoor/outdoor labels. We also considered more complex models using the additional accelerometer and temperature sensor data. In addition to logistic regression, we considered random forests [3] and transformers [27]. Each model makes a classification of whether the participant is indoor or outdoor every 30 seconds. Whereas the logistic regression and random forest models classify from features extracted from a single 30-second window of data, the transformers take several consecutive 30-second windows as input and simultaneously classify each window, giving the model a longer temporal context.

Each of these models has hyperparameters – parameters impacting model performance that need to be specified before model training, such as which features the model receives as inputs, the model size, and the amount of regularization. In order to inform our selection of hyperparameters, we performed a random search over different hyperparameters, training a model with each randomly sampled set of hyperparameters on 80% of the VLM-labelled participant set of CAPTURE24 and then assessing the performance on the withheld 20% of participants. We examined the hyperparameters of the 10 best-performing models found during random search and picked the model with the fewest parameters.

The best found transformer used a 5 minute context window, comprising 10 tokens based on sensor data from 10 consecutive 30-second windows. Each token was built from light readings (1Hz, log-transformed and min-max scaled per participant), temperature readings (1Hz, min-max scaled per participant), raw triaxial accelerometer readings (30Hz), embeddings of the accelerometer window using a pretrained foundation model (512 dimensions [34]), and the sine and cosine of the time of day and time of year. Each component was put through a linear layer, and then concatenated. The concatenated vector was then projected to the model dimension of 256 through another linear layer. The sequence of tokens were then passed through a standard transformer encoder [27], with 2 layers and 4 heads. Each output token was projected to a scalar logit and the model was trained with the binary cross-entropy loss. We assessed its performance on the manually labelled participants in Outdoor24, withheld from model selection. Participants in the ELSA validation study were withheld from model selection, allowing us to assess performance in an entirely unseen population. Additional details on model hyperparameters are provided in Section S2.

### 2.4 Outdoor time in the UK Biobank

The UK Biobank contains 7 days of wrist-worn data (Axivity AX3), collected from over 100,000 participants. The best performing model was used to classify UK Biobank participant data as indoor and outdoor at a 30-second resolution. Outdoor time per participant was then summarised as overall, daily, and hourly averages. In the absence of a concurrent ground-truth measure of outdoor time, we evaluated the model-estimated outdoor time in three ways. Firstly, we examined whether the model estimates followed expected monthly and hourly trends. We expected to observe higher amounts of outdoor time during summer months and during daylight hours. Secondly, we compared the estimates to outdoor time self-reported at baseline. Axivity AX3 devices were worn by participants from June 2013 onwards, whereas outdoor time was self-reported between 2006 and 2010, leaving a several year gap between these measurements. In order to reduce recall bias, participants were selected who both reported *time outdoors in summer* during summer and who wore Axivity devices during summer, and analogous participants were selected to make the comparison during winter. Finally, we tested whether model-estimated outdoor time showed analogous associations with self-reported health and mental health, which previous studies have noted to be associated with device-measured daylight exposure [5, 30].

### 2.5 Statistical analysis

Linear regression models provided adjusted estimates of the associations between outdoor time and (i) self-reported health and (ii) consulting a psychiatrist. Outdoor time was positively skewed. Therefore, it was transformed as log (1+ outdoor hours), resulting in it being approximately normally distributed. This transformation led us to interpret the fitted coefficients as differences relative to an assumed reference amount of outdoor time of 3.5 hours of outdoor time per day, based on the median outdoor time in the UK Biobank. As covariates, the model included age (continuous), sex, and time of year of data collection, represented as the sine and cosine of the time of year, scaled between 0 (start of year) and 2*π* radians (end of year). We used non-parametric methods to test differences in outdoor time across categorical factors without adjustment (sex, age quartiles, BMI quartiles, and season of data collection). For each factor, we conducted an omnibus test of the null hypothesis that the distribution of outdoor time was the same across different levels of the factor. Since ANOVA assumptions were violated (normality of residuals and homogeneity of variance), Kruskal–Wallis tests were used, with pairwise comparisons between levels of significant factors using Mann–Whitney U tests and Holm’s correction (*α* = 0.05).

## 3 RESULTS

### 3.1 Outdoor24: developing a wearable dataset of outdoor time

The median number of hours of outdoor time in each of the dataset splits was just over 1 hour (Table S3). The median indoor time was just over 9 hours in the manually labelled CAPTURE24 and ELSA test-set, and 13.1 hours in the CAPTURE24 train-set. We observed slightly more outdoor time in the oldest age quartile and during summer. We used a VLM to label outdoor time in the CAPTURE24 train split, saving us an estimated 45 hours of annotation time, since it took approximately 20 minutes to manually annotate outdoor time for each participant. The agreement between the manually labelled and VLM annotated participants in the CAPTURE24 test split was high, with a median Cohen’s *κ*-score of 0.89 (Q1-Q3: 0.82-0.98). We were also able to assess the performance of the VLM labelling on the manually annotated participants in the ELSA validation study. We observed a median Cohen’s *κ*-score of 0.82 (Q1-Q3=: 0.76-0.86). Besides differences in the age distribution between these two studies, there was also a difference in the image capture frequency, with images being captured with a median time between images of 24s in CAPTURE24 and 1m 20 s in the ELSA validation study.

### 3.2 Outformer: developing a wearable outdoor classifier

Transformer-based runs performed better on average than the random forest and logistic regression runs (Figure S2). Including accelerometer features was associated with better validation performance on average for all models, motivating the use of this additional modality (Figure S3). The best model achieved a median Cohen’s *κ*-score of 0.75 (Q1-Q3: 0.58-0.87) on CAPTURE24 (Table 1). On the ELSA test-set, the model achieved a *κ*-score of 0.59 (Q1-Q3: 0.44-0.69). The lower performance on this independent, older population was driven by lower recall of outdoor windows, with a median recall of 0.52 (Q1-Q3: 0.38-0.76), whilst the precision remained high, with a median precision of 0.90 (Q1-Q3: 0.65-0.94). Comparatively, our baseline model, which classifies outdoor windows from normalised light readings alone performs substantially worse, achieving a median *κ*-score of 0.33 (Q1-Q3: 0.12-0.44) on the CAPTURE24 test-set and a *κ*-score of 0.16 (Q1-Q3: 0.00-0.44) on the ELSA test-set. Performance also varied by age-quartile and season in the ELSA test-set (Table S4). Across all participant days, the mean bias associated with the best model was − 2 minutes in the CAPTURE24 test-set and − 18 minutes in the ELSA test-set, compared with − 1 hour 53 minutes and − 29 minutes, respectively, for the baseline model (Figure 2). The best model also achieved noticeably narrower error bars than the baseline model.

**Table 1:** Performance of the transformer vs. logistic regression baseline on the withheld 20 participants in CAPTURE24 and the external ELSA validation study.

|  | CAPTURE24 test |  | ELSA |  |
|  | Transformer | Logistic regression | Transformer | Logistic regression |
|---|---|---|---|---|
| Median *κ* (Q1-Q3) | 0.75 (0.58-0.87) | 0.33 (0.12-0.44) | 0.59 (0.44-0.69) | 0.16 (0.00-0.49) |
| Median recall | 0.87 (0.65-0.97) | 0.88 (0.45-1.00) | 0.52 (0.38-0.76) | 0.17 (0.00-0.48) |
| Median precision | 0.85 (0.61-0.94) | 0.35 (0.15-0.59) | 0.90 (0.65-0.94) | 0.81 (0.39-0.96) |

**Figure 1:**
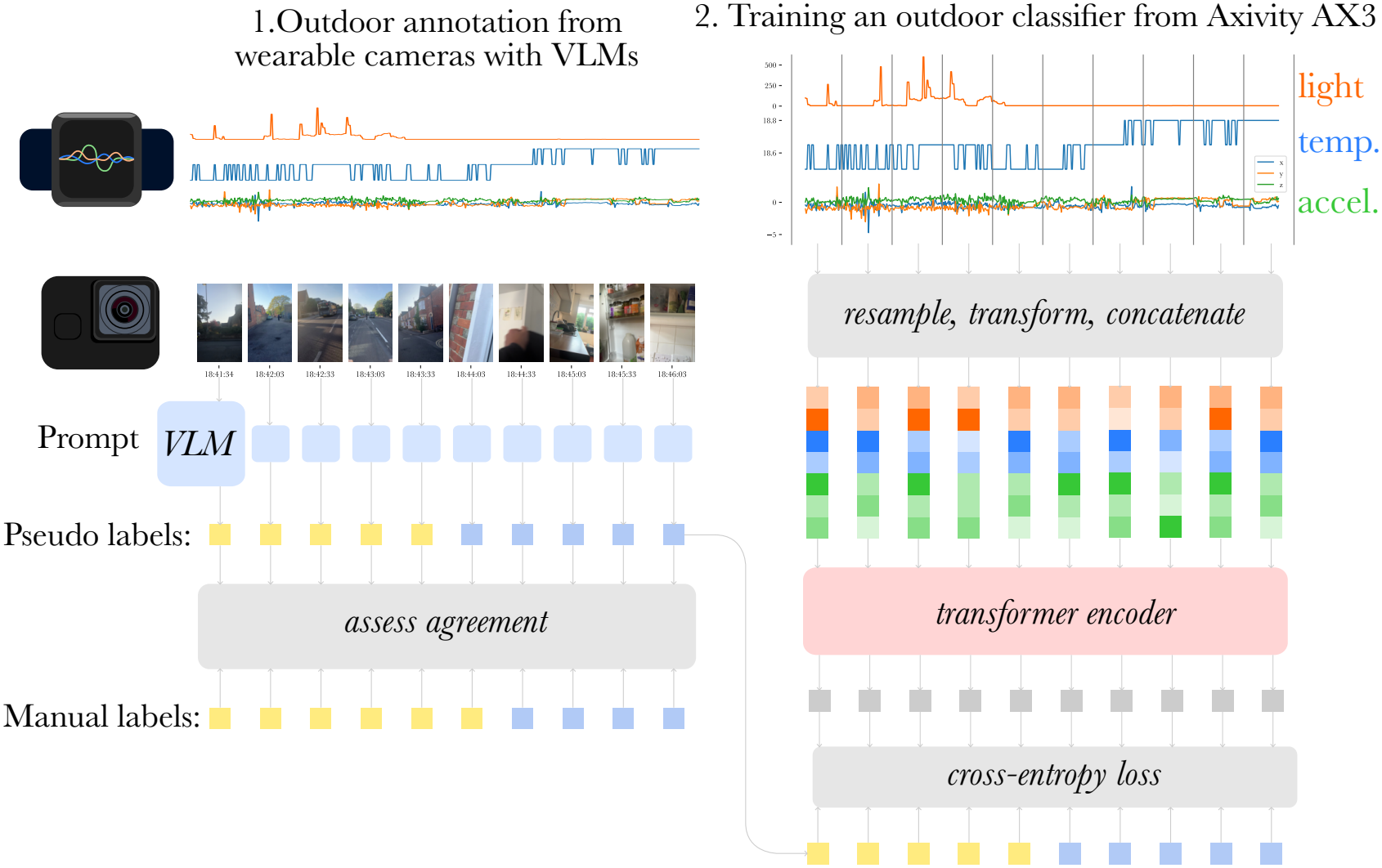
Overview of the data annotation using vision-language models, and the training procedure for the transformer-based outdoor prediction model.

**Figure 2:**
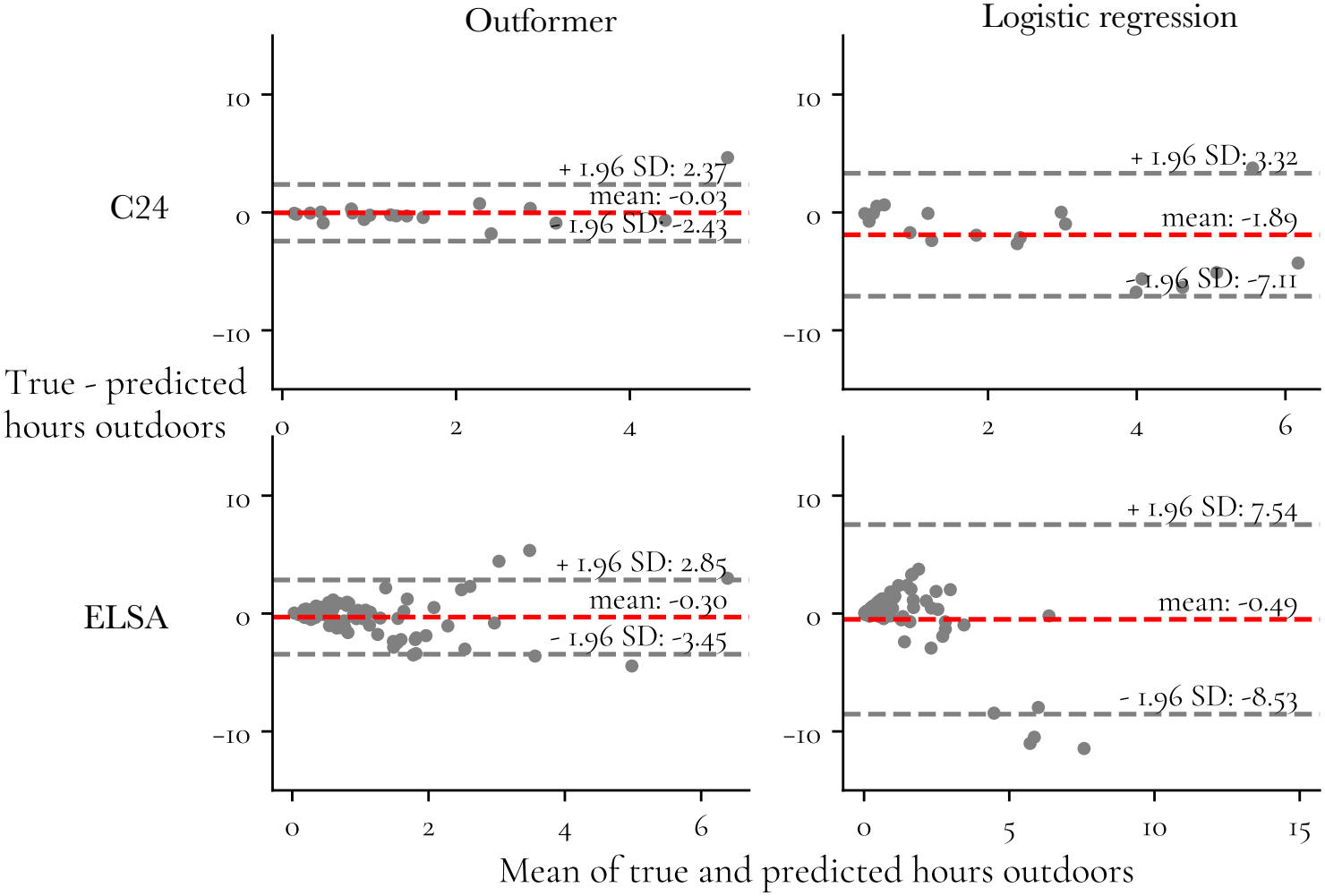
Bland-Altman plot comparing the ground-truth and the number of hours of outdoor time estimated by the Outformer and logistic regression model on the CAPTURE24 and ELSA test sets.

### 3.3 Outdoor time in the UK Biobank

There were noticeable seasonal differences in model-inferred outdoor time (Table S7) with participants spending a median time of 6 hours outdoors in summer (Q1-Q3: 3.74–8.37) compared to 2 hours in winter (Q1-Q3: 1.12–3.20; Table 2). We also observed more outdoor time on average during daytime compared to nighttime across the 24-hour day (Figure 3). Median outdoor time peaked in the third age quartile (63-68 years; median: 3.69, Q1-Q3: 1.96–6.20), i.e. around retirement age in the UK, and then declined slightly in the fourth quartile (68-79 years; median: 3.59, Q1-Q3: 1.84–6.14) (Table S8). There were significant but negligible differences in outdoor time based on sex and BMI (*ϵ*^2^ = 0.000) of a few minutes per day (Table S6, S9). Daily outdoor time had a strong positive correlation to daily device-measured light exposure (Table S5, Pearson correlation *r* = 0.89).

**Table 2:** Median model-inferred outdoor time in the UK Biobank mainly varied with season and age, and showed smaller variation with sex and BMI.

| Factor | Level | n | Median (Q1–Q3) hours |
|---|---|---|---|
| Season | Spring | 23,440 | 4.19 (2.44–6.22) |
|  | Summer | 27,259 | 6.16 (3.74–8.37) |
|  | Autumn | 30,611 | 2.79 (1.56–4.49) |
|  | Winter | 21,817 | 2.00 (1.12–3.20) |
| Sex | Female | 58,008 | 3.44 (1.80–5.84) |
|  | Male | 45,119 | 3.53 (1.89–5.94) |
| Age | 43.3–56.1 | 25,784 | 3.22 (1.75–5.44) |
|  | 56.1–63.3 | 25,780 | 3.40 (1.82–5.78) |
|  | 63.3–68.5 | 25,789 | 3.69 (1.96–6.20) |
|  | 68.5–79.0 | 25,774 | 3.59 (1.84–6.14) |
| BMI | 12.1–23.6 | 25,741 | 3.50 (1.88–5.90) |
|  | 23.6–26.1 | 25,702 | 3.50 (1.88–5.90) |
|  | 26.1–29.1 | 25,727 | 3.52 (1.86–5.97) |
|  | 29.1–67.4 | 25,714 | 3.41 (1.75–5.77) |

**Figure 3:**
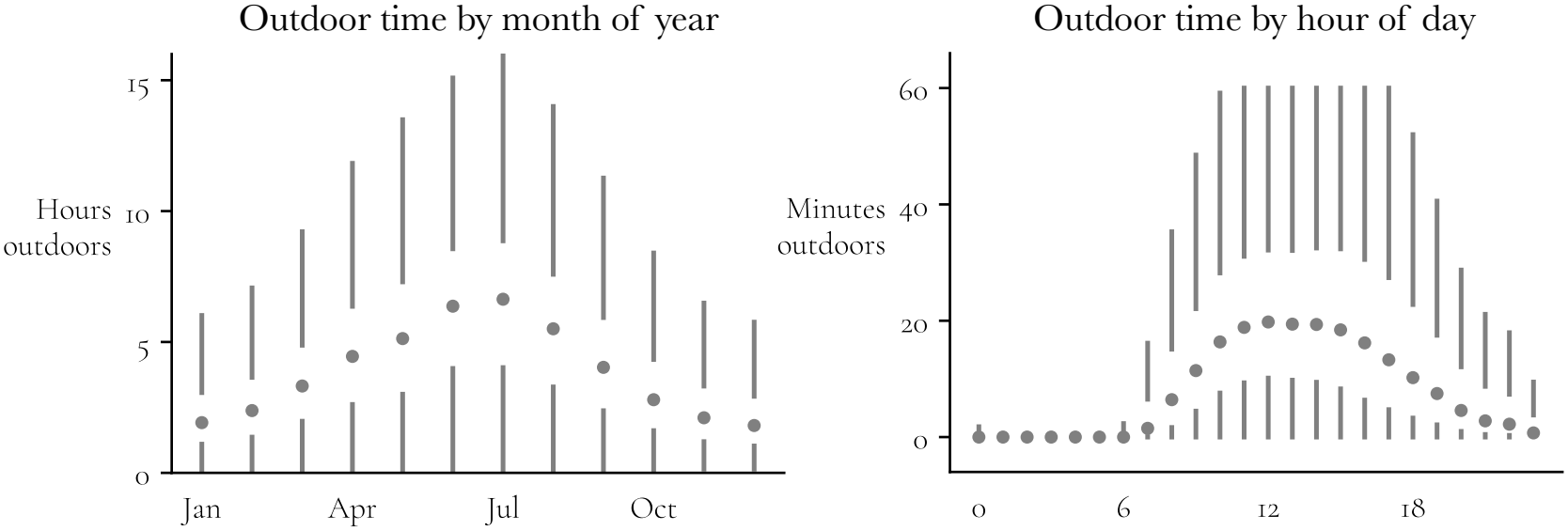
Temporal trends in model predicted outdoor time in the UK Biobank show more outdoor time during the summer months, and during daylight hours, and less during the winter months and nighttime. Medians are represented as dots. Whiskers range between the minimum and 1st quartile, and the 3rd quartile and maximum values.

We found little correlation between self-reported outdoor time (between 2006 and 2010) and model-inferred outdoor time (June 2013 onwards). Comparing the model-inferred and self-reported outdoor time, the Spearman correlation was *ρ* = 0.12 in summer, and *ρ* = 0.06 in winter. There was a 3 hour difference between the median model-inferred and self-reported outdoor time in summer (6 hours versus 3 hours respectively) and 1 hour difference in winter (2 hours versus 1 hour). Bland-Altman plots reveal larger variance in the difference between these measure for larger amounts of outdoor time (Figure S5).

Lastly, we conducted a positive control analysis to investigate the association between log(1 + outdoor hours) and: i) self-reported health; and ii) having seen a psychiatrist for anxiety, stress, tension or depression. Assuming that participants in the reference group had 3.5 hours of outdoor time per day, compared with participants with self-reported excellent health, those with self-reported poor health were predicted to have 39 fewer minutes (95% CI: 34-44) of outdoor time per day after adjustment (Table S10). Compared with participants who had not seen a psychiatrist, those who had seen one had 11 fewer minutes (95% CI: 8-14) of outdoor time per day after adjustment (Table S11).

## 4 DISCUSSION

We developed a scalable approach to estimating patterns of outdoor time from wrist-worn sensor data, using a VLM to reduce the burden of annotating training data. Our outdoor classifier demonstrated substantial agreement with human-derived annotations in held-out participants from the training population and moderate agreement in an independent population of older adults. Inferred outdoor time in over 100,000 UK Biobank participants followed expected seasonal and diurnal temporal trends. After adjustment, participants reporting poor health were predicted to spend 39 fewer minutes outdoors per day (95% CI: 34–44) than those reporting excellent health, relative to a reference of 3.5 hours of outdoor time per day (Table S10).

This work differs from prior work in three key respects: we developed and evaluated our approach in free-living conditions against a wearable camera reference, conducted evaluation in an independent population, and focused on wrist-worn Axivity AX3 devices, allowing the approach to be deployed in the UK Biobank. Several prior works report high accuracy for outdoor prediction from wearable sensors [2, 13, 15, 19, 24]. However, the use of different devices and device placement make these approaches incompatible with deployment in the UK Biobank. Several works used a light-threshold to determine outdoor periods [1, 13, 24]. Contrary to previous findings that a light-threshold approach can accurately distinguish between indoor and outdoor conditions [13, 24], we found that this approach performed poorly, approaching the level of agreement expected by chance during independent free-living evaluation (median *κ*: 0.16, Q1-Q3: 0.00-0.44). This may reflect differences in device wear between these studies, where devices were explicitly worn outside clothing [13, 24]. In this work, both random forest and transformer-based approaches benefited from including accelerometer-based features in addition to light sensor readings. The transformer was additionally able to draw on a broader 5-minute context window to inform each prediction, which may explain why it performed better than the random forest and logistic regression models, which only received features from a single 30-second window. Models trained on VLM-labelled participants performed comparably to those trained on manually labelled participants, though performance plateaued when going beyond 50 VLM-labelled participants (Figure S4). The diminishing performance gains from training on more participants from CAPTURE24 suggest the need to go beyond a single training population.

Model-inferred outdoor time was substantially higher than self-reported outdoor time, particularly in summer. However, evaluation against camera-derived annotations suggests that this discrepancy is less likely to be explained by systematic overestimation by the model. Bland-Altman analysis of the model- versus camera-inferred outdoor time in CAPTURE24 and ELSA shows that the model underestimated outdoor time by an average of 1.8 minutes per day in CAPTURE24 and by 18 minutes per day in the ELSA evaluation study (Figure 2). The lower recall and high precision observed in the ELSA validation study were driven by missed periods of outdoor time, i.e. false negative predictions. One explanation for the discrepancy is that self-reported outdoor time misses small bouts of outdoor time accumulated throughout the day. Another is that the accelerometer cohort spent more time outdoors than usual during the week of device wear. Behaviour may also have changed between the baseline questionnaire and the accelerometer assessment. We observed an increase in outdoor time with age going past retirement age (Table 2), so it is possible that outdoor time of the cohort increased in the years between baseline data collection and when wrist-worn sensor data was collected [10]. Previous epidemiological studies have relied on self-reports to quantify the frequency and duration of visits to nature [22, 28, 29]. The introduction of a device-based measure of outdoor time makes it possible to revise these findings, distinguishing between patterns of device-measured light-exposure [5, 30, 31], outdoor time, and residential green space exposure [11, 29].

This work has several strengths. Our outdoor classifier was developed and evaluated in free-living conditions, using data from 184 participants and included independent evaluation. We adopted a relatively novel annotation approach using a publicly available VLM, which reduced annotation time without a noticeable loss of accuracy. Some limitations warrant consideration. Firstly, the lower performance in the ELSA validation study suggests limitations to how well the model generalises to new populations. Secondly, we were unable to annotate outdoor periods from camera images in low-light conditions, such as nighttime. Similarly, images where the wearable camera was obscured were largely labelled as indoors by the VLM, as opposed to being flagged as not having sufficient information to label. Finally, our exploration of associations between outdoor time, seasonality, demographic information and self-reported health should only be interpreted as descriptive.

We have shown that detailed patterns of outdoor time can be inferred from wrist-worn Axivity AX3 devices in the UK Biobank using a deep learning approach, and demonstrated the potential of VLMs to reduce the burden of annotating training data. This work provides a new means of characterising outdoor behaviour at scale and lays the groundwork for future studies on its health implications.

## Data Availability

The egocentric images from these studies are not publicly available due to the sensitive nature of the images, but the labelled accelerometer data from the Oxfordshire study is publicly available at https://ora.ox.ac.uk/objects/uuid:99d7c092-d865-4a19-b096-cc16440cd001. Wearable data from the ELSA validation study will be made publicly available in 2027.

https://github.com/OxWearables/outformer

## 5 DATA AVAILABILITY

The CAPTURE-24 dataset is publicly available and can be found here:

https://ora.ox.ac.uk/objects/uuid:99d7c092-d865-4a19-b096-cc16440cd001

## 6 CODE AVAILABILITY

Code to infer outdoor time from wrist-worn Axivity AX3 devices can be found here: https://github.com/OxWearables/outformer

## 8 ACKNOWLEDGEMENTS

Abram Schonfeldt is supported by the EPSRC Centre for Doctoral Training in Health Data Science (EP/S02428X/1).

Eleanor Wiesler was supported by funding from the Harvard Global Health Institute. Eleanor Wiesler would like to acknowledge and thank Scott Small for conversations that inspired the idea to study light sensor data with Axivity AX3 devices.

Aiden Doherty’s research team is supported by a range of grants from the Welcome Trust [223100/Z/21/Z, 227093/Z/23/Z], Novo Nordisk, Swiss Re, Boehringer Ingelheim, National Institutes of Health’s Oxford Cambridge Scholars Program, EPSRC Centre for Doctoral Training in Health Data Science (EP/S02428X/1), and the British Heart Foundation Centre of Research Excellence (grant number RE/18/3/34214). For the purpose of open access, the author(s) has applied a Creative Commons Attribution (CC BY) license to any Author Accepted Manuscript version arising.

## 9 AUTHOR CONTRIBUTIONS

Abram Schönfeldt proposed using a VLM to automate labelling of outdoor periods, proposed the transformer-based approach, performed all the analysis in this manuscript, and wrote the manuscript. Eleanor Wiesler proposed the idea of measuring outdoor periods using the Axivity AX3, performed preliminary analysis using a clustering approach, and helped write the manuscript. Ronald Clark helped design the transformer model. Laura Brocklebank helped revise the manuscript. Abram and Laura Brocklebank manually annotated the data. Shing Chan supervised the preliminary analysis, provided advice on experiments, and scaling inference on the UK Biobank. Aiden Doherty, Ben Maylor and Ronald Clark supervised this research. All authors reviewed and helped revise the final manuscript.

