## Supplementary material for "Outformer: inferring outdoor time from wearables at scale"


Abram Schönfeldt*
Nuffield Department of Population Health, University of Oxford
Oxford, UK
abram.schonfeldt@ndph.ox.ac.uk

Eleanor Wiesler*
Department of Mathematics, Harvard University
Cambridge, Massachusetts, USA
ewiesler@college.harvard.edu

Shing Chan Chang
Nuffield Department of Population Health, University of Oxford
Oxford, UK
shingchang@ndph.ox.ac.uk

Laura Brocklebank
Nuffield Department of Population Health, University of Oxford
Oxford, UK
laura.brocklebank@ndph.ox.ac.uk

Ben Maylor
Nuffield Department of Population Health, University of Oxford
Oxford, UK
ben.maylor@ndph.ox.ac.uk

Ronald Clark
Department of Computer Science, University of Oxford
Oxford, UK
ronald.clark@cs.ox.ac.uk

Aiden Doherty†
Nuffield Department of Population Health, University of Oxford
Oxford, UK
aiden.doherty@ndph.ox.ac.uk


#### S1 DENSITY OF LUX READINGS IN INDOOR AND OUTDOOR ENVIRONMENTS

In order to visually assess whether a univariate lux threshold approach might work, we plotted kernel density estimates of light readings captured in indoor and outdoor environments from the CAPTURE24 study (Figure S1). The large overlap of low-light readings captured in both environments provides initial evidence that no lux threshold approach will be able to perfectly distinguish between readings captured in indoor and outdoor environments.

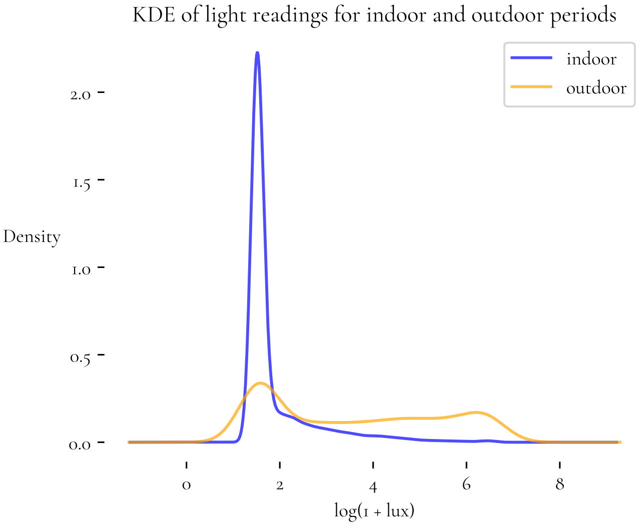


**Figure S1: Kernel density estimates of log-transformed light readings captured in indoor and outdoor environments. While outdoor readings exhibit more density at higher values, readings in both environments exhibit a peak in the density at $\log(1 + \textbf{lux}) \approx 1.5$.**

#### S2 HYPERPARAMETERS

We considered three different models - logistic regression, random forests and transformers. For each model, we performed a random search over hyperparameters. Figure S2 shows the variation in model performance across the sampled hyperparameters.

Logistic regression and random forests took in a vector of inputs derived from 30 seconds of Axivity AX3 data, and output a scalar value indicating how likely the 30 seconds periods is to be captured outdoors versus indoors. In order to summarise 30 seconds of light (captured at 1Hz), temperature (1Hz), triaxial accelerometer data (captured at 100 Hz), and the time-stamps as scalar values, we explored various transformations. We took the mean of the light and temperature readings over the 30 second windows, and then explored either leaving the data un-normalised, or normalised based on the minimum and maximum values observed for the participant. We also explored log transforming the light readings. For triaxial accelerometer data, we first collapsed the 3 dimensions onto one by computing the euclidean norm of the readings, subtracting one and clipping all values to be positive. We then summarised the 30 second 1-dimensional readings by taking the five number summary, and by estimating the power spectral density. We also explored including temporal information about the time of day and the time of year when each 30 second window occurred. We hypothesised this might help the model learn relationships between temperature, light and the season and time of day. The time of day was converted to the proportion of the day that had passed, and the time of year was converted to the proportion of the year that had passed which were then summarised using the sine and cosine of these proportions times two pi.

*Joint first authors
†Corresponding author

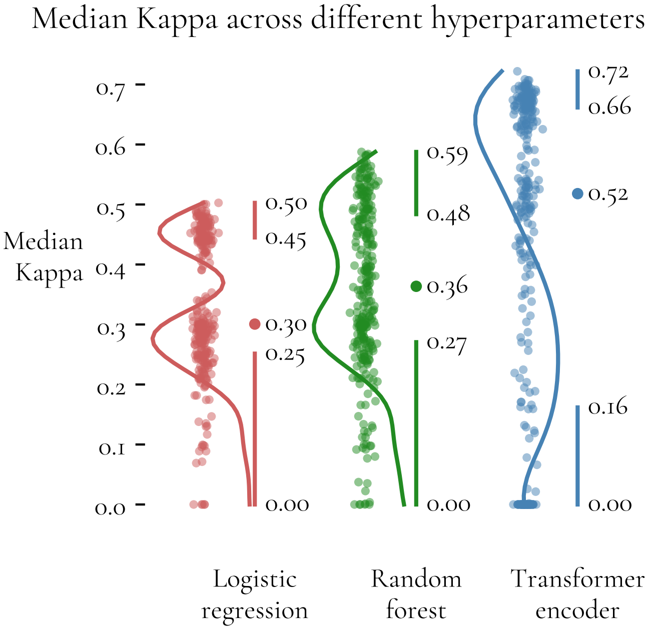


**Figure S2: Quartile and density plots of the performance of models with different randomly sampled hyperparameters.**

For the transformer, we took in a sequence of 30 second windows and simultaneously predicted how likely each 30 window was to have occurred indoors or outdoors. For each 30 second windows, we downsampled the modalities to 1Hz for light, temperature and time and 30 Hz for accelerometer. We then applied a linear projection to these readings, varying the size of the linear projection. We varied the number of model layers, heads and the dimension of the model hidden states. We varied the amount of drop-out and weight decay. We also explored different approaches to encoding positional information, considering sinusoidal embeddings, learnt embeddings and including the sin and cosine of the time of day and year of each window. The hyperparameters settings of the best-found transformer model are presented in Table S1.

The result of training models with different modalities as inputs, and, for the transformer, allowing each modality to be projected to varying dimensions, is shown in Figure S3.

#### S3 DEMOGRAPHIC INFORMATION

We provide the number of participants in the different datasets in Table S2. The median hours of indoor and outdoor time in each dataset split, broken down by the same characteristics, are given in Table S3. We further break down the performance of the best-found model in different subsets of the ELSA validation study in Table S4. There were more female participants than male participants in each data-set, and less data captured during the winter months.

#### S4 SCALING

Using VLMs to annotate outdoor periods helped save time that would be spent manually creating annotating training data, though potentially at the expense of performance since we now train models on imperfect labels. Assuming that performance continues to improve as we gather more labelled data, can training models on more imperfectly labelled data always match the performance of training models on a certain amount perfectly labelled data. Does having imperfect labels place a lower upper-bound on the performance that a model can achieve, or is this performance drop marginal?

**Table S1: Hyperparameter settings of the best-found transformer model.**

| Hyperparameter | Value |
| --- | --- |
| *Input* | |
| Context window | 300 s (10 tokens) |
| Token length | 30 s |
| Window stride | 60 s |
| *Input projection dimensions* | |
| Light (log, min-max scaled) | 32 |
| Temperature (min-max scaled) | 32 |
| Acceleration, per axis ($x$, $y$, $z$) | 128 |
| Acceleration, SSL embedding | 256 |
| Time of day, sine and cosine | 4 each |
| Time of year, sine and cosine | 4 each |
| *Transformer encoder* | |
| Hidden dimension | 256 |
| Feed-forward dimension | 256 |
| Layers | 2 |
| Attention heads | 4 |
| Dropout | 0.05 |
| Positional encoding | None |
| *Training* | |
| Optimiser | AdamW |
| Learning rate | LR finder |
| $\beta_1$, $\beta_2$ | 0.9, 0.999 |
| Weight decay | 0.06 |
| Batch size | 2048 |
| Maximum epochs | 100 |
| Early-stopping patience | 10 checks |
| Minority-class upsampling | Yes |
| Modality dropout | No |
| *Prediction* | |
| Decision threshold | 0.5 |
| Temporal smoothing | None |

To investigate this for our task of outdoor recognition, we compared the performance of models trained on increasing amounts of VLM-labelled and manually-labelled data over the range of participants which we had manual labels for (20 in CAPTURE24 and 15 in the ELSA validation study), and we also looked at how performance continues to improve when using VLM labels for up to 100+ participants. For each varying sized training dataset, we varied the model size, whether we use manually- or VLM-derived labels and assessed performance on unseen participants within the training population.

In Figure S4, we observe performance improving with increasing number of either manually labelled or VLM labelled participants

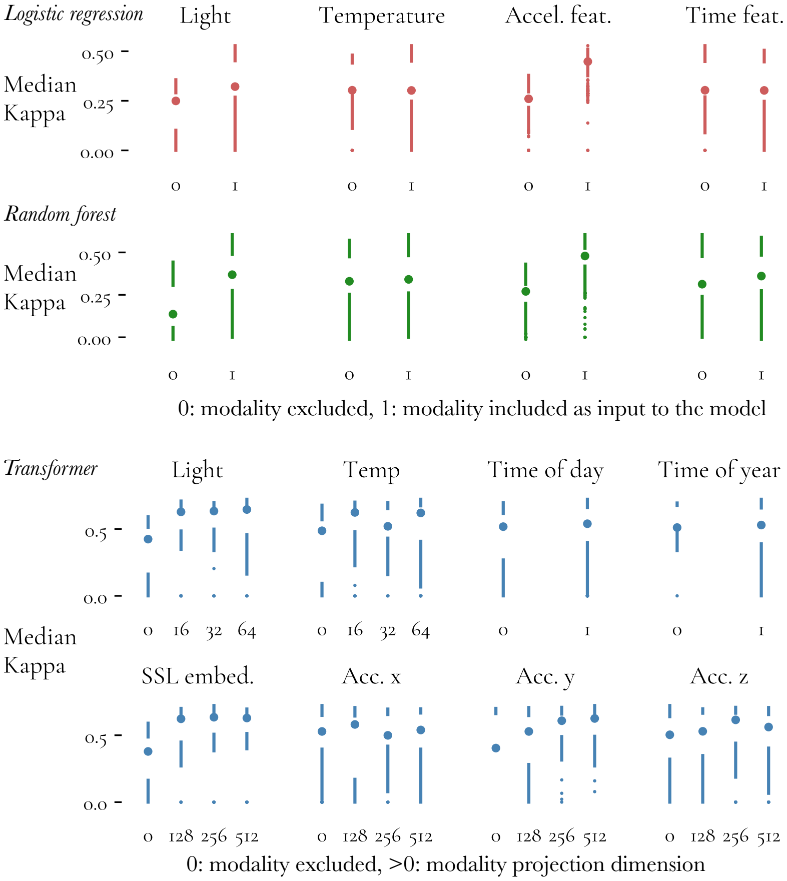


**Figure S3: Quartile plots of performance of models trained with varying input modalities.**

**Table S2: Number of participants in different data splits.**

| | CAPTURE24 train | CAPTURE24 test | ELSA |
|---|---|---|---|
| Sex: | | | |
| Female | 84 | 16 | 20 |
| Male | 51 | 3 | 10 |
| Age (CAPTURE24/ELSA) | | | |
| 30- / 56- | 39 | 4 | 11 |
| 30-37 / 56-64 | 33 | 5 | 7 |
| 37-53 / 64-75 | 34 | 4 | 7 |
| 53+ / 75+ | 28 | 6 | 5 |
| Season: | | | |
| Spring | 56 | 7 | 5 |
| Summer | 33 | 7 | 12 |
| Autumn | 37 | 4 | 10 |
| Winter | 9 | 1 | 3 |

from 1 to 20 participants, though there is a lot of variation in the performance on these small subsets. We were only able to continue to explore the scaling performance with VLM labels up to 100+ participants, which reveals that performance begins to plateau at around 50 participants. In order to assess the performance on the same labelled subset of the dataset, we used participants not sampled for the manually labelled training to estimate each runs performance, though this means that we end up estimating the performance on increasingly fewer participants for the runs with many participants, which contributes to the variance in these estimates.

**Table S3: Median (Q1-Q3; number of participants) number of hours of indoor and outdoor time in each of the dataset splits. Median number of outdoor time is further broken down by demographic information and seasons.**

| Median (Q1-Q3) hours: | CAPTURE24 train | CAPTURE24 test | ELSA |
| --- | --- | --- | --- |
| Indoor | 13.1 (10.8-14.5) | 9.3 (7.7-11.9) | 9.5 (6.8-10.8) |
| Outdoor | 1.1 (0.7-2.1) | 1.1 (0.5-2.0) | 1.2 (0.9-1.7) |
| Sex: | | | |
| Female | 1.1 (0.6-1.9) | 0.9 (0.4-2.5) | 1.2 (1.0-1.9) |
| Male | 1.5 (0.7-2.8) | 1.2 (1.2-1.3) | 1.2 (0.6-1.7) |
| Age (CAPTURE24/ELSA) | | | |
| 30- / 56- | 0.9 (0.6-1.4) | 1.3 (1.1-1.8) | 1.2 (1.0-2.4) |
| 30-37 / 56-64 | 1.1 (0.5-1.8) | 0.4 (0.1-0.6) | 1.2 (1.2-2.2) |
| 37-53 / 64-75 | 1.4 (0.8-2.5) | 0.5 (0.2-0.9) | 1.2 (1.1-1.5) |
| 53+ / 75+ | 2.0 (0.7-3.3) | 1.9 (1.1-3.7) | 0.7 (0.5-0.7) |
| Season: | | | |
| Spring | 1.4 (0.7-2.5) | 1.1 (0.9-1.9) | 0.8 (0.7-1.2) |
| Summer | 2.1 (0.9-3.1) | 1.2 (0.2-2.2) | 1.2 (1.1-2.3) |
| Autumn | 1.0 (0.6-1.4) | 0.7 (0.3-1.3) | 1.2 (1.1-1.6) |
| Winter | 0.5 (0.4-0.6) | 0.9 (0.9-0.9) | 1.1 (0.8-2.4) |

**Table S4: Performance of the model in the independent ELSA dataset by sex, age and season.**

| | Median $\kappa$ (Q1-Q3; N) | Recall (Q1-Q3; N) | Precision (Q1-Q3; N) |
| --- | --- | --- | --- |
| Sex: | | | |
| Female | 0.62 (0.32-0.78; 20) | 0.55 (0.33-0.77; 20) | 0.90 (0.65-0.94; 20) |
| Male | 0.57 (0.51-0.66; 10) | 0.50 (0.41-0.62; 10) | 0.86 (0.69-0.93; 10) |
| Age quartile: | | | |
| 56- | 0.57 (0.40-0.65; 11) | 0.49 (0.41-0.67; 11) | 0.84 (0.73-0.93; 11) |
| 56-64 | 0.70 (0.58-0.88; 7) | 0.66 (0.50-0.85; 7) | 0.94 (0.86-0.95; 7) |
| 64-75 | 0.48 (0.13-0.73; 7) | 0.36 (0.21-0.66; 7) | 0.90 (0.77-0.96; 7) |
| 75+ | 0.57 (0.56-0.61; 5) | 0.46 (0.41-0.74; 5) | 0.65 (0.56-0.91; 5) |
| Season: | | | |
| Spring | 0.61 (0.20-0.80; 5) | 0.76 (0.19-0.80; 5) | 0.53 (0.53-0.87; 5) |
| Summer | 0.53 (0.38-0.67; 12) | 0.50 (0.35-0.64; 12) | 0.85 (0.65-0.92; 12) |
| Autumn | 0.63 (0.50-0.68; 10) | 0.57 (0.42-0.79; 10) | 0.92 (0.83-0.94; 10) |
| Winter | 0.57 (0.52-0.68; 3) | 0.41 (0.40-0.56; 3) | 0.99 (0.96-0.99; 3) |

### S5 OUTDOOR TIME IN THE UK BIOBANK

#### S5.1 Mean outdoor time by mean lux

Overall model-estimated outdoor time showed was largely explained by overall lux readings over the 7 days. This is in contrast to the difficulty to predict outdoor periods from short periods of lux readings, where mean lux was a poor predictor of outdoor time. We show the equation for the liner regression in Table S5.

#### S5.2 Median outdoor time by season, sex, age and BMI

Table 2 of the main text shows the median outdoor hours across season, sex, age and BMI. The largest differences were associated with season. Median outdoor time initially increases with the first three age quartiles, and then declines for the final age quartile.

We conducted Kruskal-Wallis tests to assess whether there were significant differences in the distributions of outdoor time across age, sex, BMI, and season (Table S6). Follow-up pairwise comparison between levels of each factor were conducted using Mann-Whitney U tests, with p-values adjusted for multiple comparisons using the Holm-Bonferroni correction ($\alpha = 0.05$). Men spent slightly more time outdoors than women (median difference 6 minutes per day, Mann-Whitney U $p < 0.001$, Cliff's $\delta = 0.02$), although the effect size indicates this difference is negligible. Pairwise differences in outdoor time by season are shown in Table S7, age in Table S8, and BMI in Table S9.

#### S5.3 Bland-Altman plots

We present a Bland-Altman plot comparing model-inferred and self-reported outdoor time in Figure S5. Self-reports were collected at baseline, and model-inferred outdoor time is based on Axivity AX3 data collected for the accelerometer sub-study of the UK Biobank.

#### S5.4 Regression coefficients

We present the model coefficients from fitting a linear model to predict $\log(1 + \text{daily outdoor hours})$, adjusting for sex, age and season of data collection, from self-reported health (Table S10),

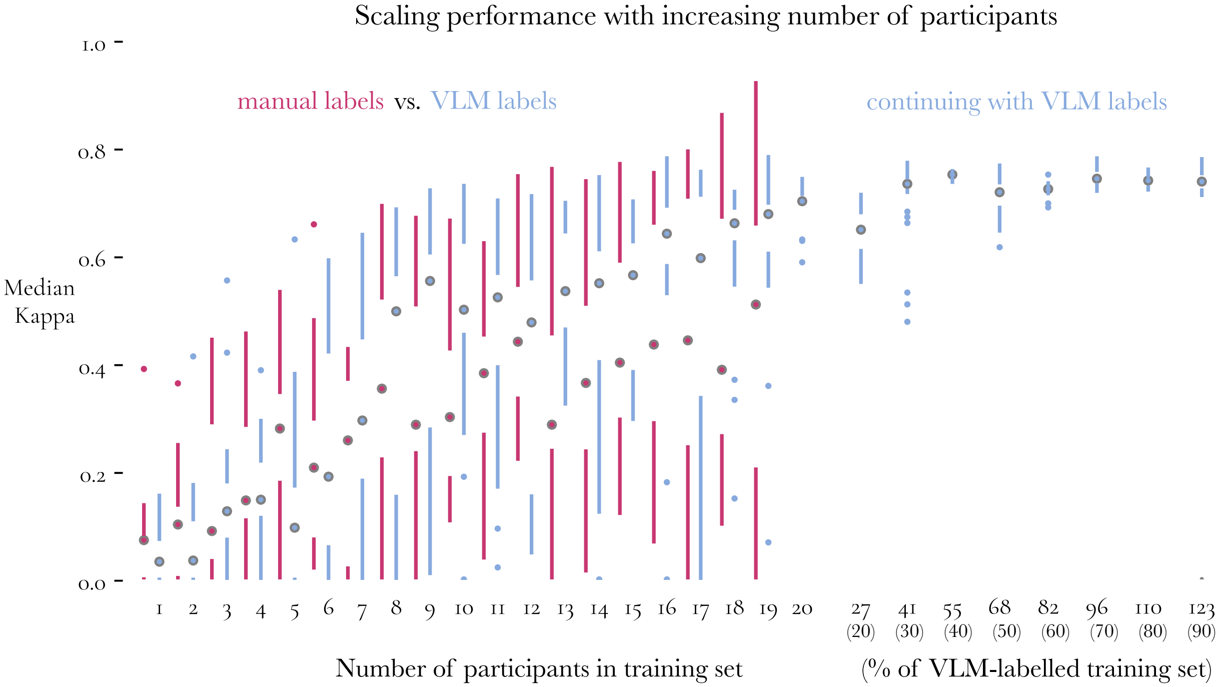


**Figure S4: Model performance on unseen, manually annotated participants in CAPTURE24 trained on increasing numbers of either manually annotated or VLM annotated participants.**

**Table S5: Regression of outdoor hours on mean lux (N = 103,152). Coefficient for lux represents the change in mean outdoor hours per unit increase in mean lux.**

| Variable | Coefficient | Std. Error | t | p-value |
| --- | --- | --- | --- | --- |
| Constant | 1.1576 | 0.0060 | 192.89 | <0.001 |
| Mean lux | 0.0366 | 0.0001 | 642.83 | <0.001 |

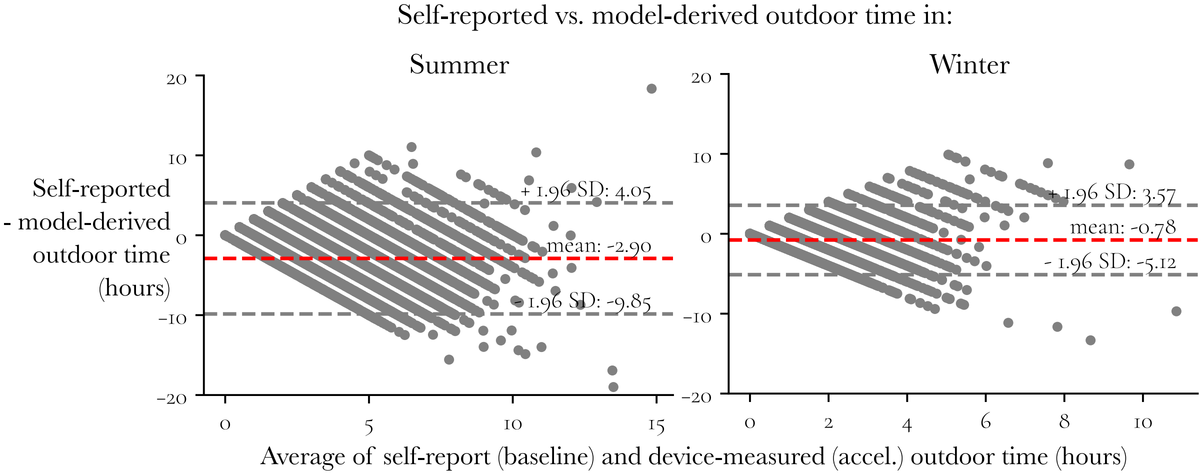


**Figure S5: Bland-Altman comparison of model-inferred and self-reported outdoor time. Self-reports were collected at baseline, and model-inferred outdoor time is based on Axivity AX3 data collected for the accelerometer sub-study of the UK Biobank.**

**Table S6: Kruskall-Wallis tests for differences in median outdoor time based on different factors.**

| Factor | Levels (k) | N | p-value | Effect size ($\epsilon^2$) |
| --- | --- | --- | --- | --- |
| Sex | 2 | 103,127 | <0.001 | 0.000 |
| Age quartile | 4 | 103127 | <0.001 | 0.003 |
| BMI quartile | 4 | 102884 | <0.001 | 0.000 |
| Season of collection | 4 | 103127 | <0.001 | 0.239 |

**Table S7: Pairwise comparisons for median outdoor time (hours/day) by season.**

| Group 1 | Group 2 | Adjusted p-value | Median diff. (h/day) | Effect size (Cliff's $\delta$) |
| --- | --- | --- | --- | --- |
| Autumn | Spring | <0.001 | -1.40 | -0.291 |
| Autumn | Summer | <0.001 | -3.38 | -0.553 |
| Autumn | Winter | <0.001 | 0.79 | 0.239 |
| Spring | Summer | <0.001 | -1.98 | -0.319 |
| Spring | Winter | <0.001 | 2.18 | 0.507 |
| Summer | Winter | <0.001 | 4.16 | 0.709 |

**Table S8: Pairwise comparisons for median outdoor time (minutes/day) by age.**

| Group 1 | Group 2 | Adjusted p-value | Median diff. (min/day) | Effect size (Cliff's $\delta$) |
| --- | --- | --- | --- | --- |
| 43.3–56.1 | 56.1–63.3 | <0.001 | -11 | -0.040 |
| 43.3–56.1 | 63.3–68.5 | <0.001 | -28 | -0.087 |
| 43.3–56.1 | 68.5–79.0 | <0.001 | -22 | -0.068 |
| 56.1–63.3 | 63.3–68.5 | <0.001 | -17 | -0.048 |
| 56.1–63.3 | 68.5–79.0 | <0.001 | -11 | -0.029 |
| 63.3–68.5 | 68.5–79.0 | <0.001 | 6 | 0.018 |

**Table S9: Pairwise comparisons for median outdoor time (minutes/day) by BMI.**

| Group 1 | Group 2 | Adjusted p-value | Median diff. (min/day) | Effect size (Cliff's $\delta$) |
| --- | --- | --- | --- | --- |
| 12.1–23.6 | 23.6–26.1 | 1 | 0 | 0.001 |
| 12.1–23.6 | 26.1–29.1 | 1 | -1 | -0.002 |
| 12.1–23.6 | 29.1–67.4 | <0.001 | 6 | 0.026 |
| 23.6–26.1 | 26.1–29.1 | 1 | -1 | -0.003 |
| 23.6–26.1 | 29.1–67.4 | <0.001 | 6 | 0.025 |
| 26.1–29.1 | 29.1–67.4 | <0.001 | 7 | 0.028 |

and seeing a psychiatrist for nerves, anxiety, tension or depression (Table S11).

**Table S10: Regression of log(1 + outdoor hours) on self-reported health status, adjusted for age, sex, and season (N = 103,127). Coefficients for health status are relative to self-reported excellent health.**

| Variable | Coefficient | Std. Error | t | p-value |
|---|---|---|---|---|
| Sex (male) | 0.0247 | 0.003 | 7.78 | <0.001 |
| Age at recruitment (years) | 0.0049 | 0.000 | 24.22 | <0.001 |
| Season (cos) | -0.4321 | 0.002 | -190.26 | <0.001 |
| Season (sin) | 0.0366 | 0.002 | 16.70 | <0.001 |
| Health: Poor | -0.1553 | 0.010 | -15.03 | <0.001 |
| Health: Fair | -0.0886 | 0.005 | -17.07 | <0.001 |
| Health: Good | -0.0356 | 0.004 | -9.05 | <0.001 |

**Table S11: Regression of log(1 + outdoor hours) on history of seeing a psychiatrist for nerves, anxiety, tension, or depression, adjusted for age, sex, and season (N = 102,830). Coefficient for psychiatrist visit is relative to participants who had not seen a psychiatrist.**

| Variable | Coefficient | Std. Error | t | p-value |
|---|---|---|---|---|
| Sex (male) | 0.0210 | 0.003 | 6.59 | <0.001 |
| Age at recruitment (years) | 0.0048 | 0.000 | 23.84 | <0.001 |
| Season (cos) | -0.4319 | 0.002 | -189.60 | <0.001 |
| Season (sin) | 0.0366 | 0.002 | 16.64 | <0.001 |
| Psychiatrist visit | -0.0414 | 0.005 | -7.94 | <0.001 |
